# Differential microglial involvement in grey and white matter in frontotemporal dementia: PET, blood, clinical, and post mortem correlates

**DOI:** 10.64898/2026.12.02.26369483

**Authors:** Harry Crook, Davi S Vontobel, Young T Hong, Sebastian N Roemer-Cassiano, Meira Van Schaik, Noah Shapiro, P Simon Jones, W Richard Bevan-Jones, Elijah Mak, Amanda Heslegrave, Henrik Zetterberg, Kieren S. J. Allinson, Maria Grazia Spillantini, Nicolai Franzmeier, Matthias Brendel, Tim D Fryer, James B Rowe, John T O’Brien, Maura Malpetti

## Abstract

**Background:** Increased microglial activation has been observed in cortical grey matter (GM) of people with frontotemporal dementia (FTD), both in vivo with translocator protein (TSPO) positron emission tomography (PET) and at post mortem. Although white matter (WM) changes are common in FTD, the degree and significance of microglial activation in WM is not established. We determined separate WM and GM TSPO binding estimates from PET and their associations with clinical outcomes, blood-derived immune profiles, and post-mortem microglial burden.

**Methods:** Twenty-seven participants with FTD and 15 controls underwent [^11^C]PK11195 PET, blood sampling, and neuropsychological assessment. Whole cortex and regional binding potentials (BP_ND_) were extracted from WM and GM, each thresholded at >50% tissue probability. WM and GM BP_ND_ were compared between groups and correlated with clinical scores and serum inflammatory proteins. Ten patients with FTD who had undergone PET scanning donated brain tissue post mortem. This was assessed with CD68 immunohistochemistry.

**Results:** [^11^C]PK11195 BP_ND_ was elevated in WM compared to GM in both controls and FTD (p<0.01), while regional comparisons between patients with FTD and controls showed that 10/23 WM regions and 1/23 GM regions had greater BP_ND_ in FTD (FDR-corrected p<0.05). The regional patterns of GM-vs-WM CD68 staining at post-mortem reflected the ante-mortem BP_ND_ GM-vs-WM differences (pooled Spearman r=0.37, 95%CI:0.07-0.60; one-sample t-test on Fisher-z values, t(9)=3.10, p=0.006). WM BP_ND_ in frontotemporal and insula regions correlated more strongly with cognitive performance, decline, and behavioural severity than GM BP_ND_. Principal component analysis revealed a brain-wide pattern of increased BP_ND_ in WM which associated with symptom severity, with only limited associations in GM. Eleven inflammatory proteins were upregulated in FTD, and these correlated with the central inflammatory profile in WM determined with TSPO PET.

**Conclusions:** The microglial signal in WM is greater in FTD than in controls in disease-associated brain regions and correlates more strongly than the GM signal with cognitive and behavioural impairments, and with blood-based inflammatory signatures. The ante mortem GM-vs-WM TSPO PET difference is reflected at post-mortem. The involvement of microglial reactivity in WM may be a key factor associated with the pathophysiology of FTD.

## Background

Frontotemporal dementia (FTD) is a pathologically and clinically heterogeneous group of neurodegenerative conditions with a range of distinct and overlapping symptoms (1). Behavioural variant FTD (bvFTD) is characterised clinically by disinhibition, apathy, and compulsive/ritualistic behaviours (2), non-fluent primary progressive aphasia (nfvPPA) is characterised by agrammatism, effortful speech, and impaired comprehension, and semantic variant primary progressive aphasia (svPPA) is associated with impaired word retrieval, impaired repetition of speech, and errors in spontaneous speech (3).

Pathologically, FTD is primarily underpinned by frontotemporal lobar degeneration (FTLD). Between individuals with the same clinical presentation, several different underlying pathological processes including misfolded and aggregated tau, TAR DNA-binding protein 43 (TDP-43), FUS–Ewing sarcoma–TAF15 family, and ubiquitin proteasome system proteins can be involved (4). This pathological heterogeneity, as well as the lack of specific biomarkers, makes a clinicopathological diagnosis in life extremely difficult.

One underlying mechanism that is common across many neurodegenerative diseases, including FTD, is chronic neuroinflammation (5). Positron emission tomography (PET) targeting the translocator protein (TSPO) has shown increased neuroinflammation in disease-associated regions in patients with FTD (6–9), with increased TSPO binding associated with faster cognitive decline (10).

Previous TSPO PET studies often used large brain regions of interest, based on standardised atlases, that include both grey and white matter portions within each region. However, this approach may not capture differences in microglia observed in human post-mortem studies (11), which showed overall higher microglial abundance in the white matter than in the grey. In line with this evidence, we have shown that the colocalisation between microglial cells (identified by IBA1 staining, a microglial membrane marker) and TSPO is more strongly elevated in white matter of post mortem human brain tissues from people with progressive supranuclear palsy and FTD as compared to grey matter (12, 13). This suggests that the quantification of the TSPO PET signal in white-vs-grey matter separately warrants exploration. Similar TSPO PET studies in multiple sclerosis have found that increased TSPO binding in normal appearing white matter correlates with smaller brain volume (14) and clinical disease progression in the absence of relapses (15), despite the measured microglial reactivity being some distance from any active or inactive lesion sites. In addition, diffusion magnetic resonance imaging (MRI) has identified widespread white matter damage in patients with FTD, at a greater extent than controls and patients with Alzheimer’s disease (16–18). Studies in familial FTD suggest that white matter integrity loss may occur up to 30 years before the onset of symptoms in FTD (19), while post-mortem analyses demonstrate widespread axonal damage in the white matter of patients with FTD (20). Taken together these findings highlight the importance of white matter changes in FTD and how TSPO binding in white matter may provide further insights into the disease mechanism, despite being previously overlooked in TSPO PET studies in FTD.

We therefore compared the TSPO binding in white and grey matter in a cohort of people with FTD, and asses the relationship of microglial reactivity in the two compartments with cognitive and behavioural measures, and blood-based immune profiles.

## Methods

### Aim, design and setting of the study

The aim of this study was to directly compare TSPO binding in grey and white matter in patients with FTD using PET and determine how TSPO binding in these two tissue compartments associates with cognition, behavioural symptoms, and the blood-based inflammatory profile. We also aimed to establish whether the grey and white matter TSPO PET signal we see in life is consistent with post-mortem findings within the same individuals. Therefore, we conducted an observational study of patients with FTD and control participants who underwent TSPO PET scanning as part of the Neuroimaging of Inflammation in Memory and Related Other Disorders (NIMROD) study (21), which took place on the Cambridge Biomedical Campus, Cambridge, UK.

### Participants

Twenty-seven patients with FTD were recruited as part of the NIMROD study (21) from the Cambridge NHS dementia-specialist clinics. Nine patients met the clinical diagnostic criteria for bvFTD (2), 9 met the criteria for nfvPPA and 9 for svPPA (3). Fifteen age- and sex-matched controls were also recruited to the study. Ten out of the 27 patient participants donated their brains to the Cambridge Brain Bank. The mean time from PET scan to post mortem was 66.7 months (±32.3 months, median time=59.5 months, range=7-124 months).

All participants provided written informed consent. The NIMROD protocol was approved by the National Research Ethics Service’s East of England Cambridge Central Committee and the UK Administration of Radioactive Substances Advisory Committee.

### Imaging data acquisition and processing

PET with the TSPO radiotracer [^11^C]PK11195 and structural MRI data were acquired and processed using previously described methods (8, 21). Briefly, 75-minuite dynamic TSPO PET scans were acquired using GE Advance and GE Discovery 690 PET/CT (GE Healthcare) scanners, while Siemens Magnetom Tim Trio and Verio scanners (Siemens Healthineers) were used to perform MRI with an MPRAGE T1-weighted (T1w) sequence for grey matter, white matter, and cerebrospinal fluid (CSF) tissue segmentation, and fluid-attenuated inversion recovery (FLAIR) for quantification of white matter hyperintensities (WMHs).

Each T1w image was non-rigidly registered to the ICBM2009a template brain using ANTS (http://www.picsl.upenn.edu/ANTS/) and the inverse transform was applied to a modified version of the Hammers atlas (22) (resliced from MNI152 to ICBM2009a space) to bring the regions of interest (ROIs) to subject MRI space. The T1w images were segmented into grey matter, white matter and CSF with SPM12 (https://www.fil.ion.ucl.ac.uk/spm/software/spm12/), and used to create subject-specific grey matter and white matter masks using a threshold of >50% probability of in each tissue type. The Hammers atlas ROIs were then masked with the >50% grey matter and >50% white matter masks to produce two sets of ROIs.

The aligned dynamic [^11^C]PK11195 PET image series for each scan was rigidly co-registered to the T1w MRI image. Supervised cluster analysis was used to determine the reference tissue time–activity curve for [^11^C]PK11195 in GM and WM (23). Before kinetic modelling, ROI [^11^C]PK11195 PET data were corrected for partial volume effects from CSF. [^11^C]PK11195 non-displaceable binding potential (BP_ND_) for both grey and white matter were calculated in 23 cortical ROIs, as well as within the global >50% probability mask for each tissue type. For direct regional comparison with post-mortem tissue, BP_ND_ was also determined for a cortical Brodmann areas (BA) using the MRIcron digital Brodmann atlas.

WMH volume was quantified with T1-weighted and FLAIR images derived from the MRI scan using FSL TrUE-Net (24).

### Neuropsychological assessment

Participants underwent a standard battery of cognitive and clinical assessments, which included the revised versions of the Addenbrooke’s Cognitive Examination (ACE-R) to assess global cognition, and the Cambridge Behavioural Inventory (CBI-R) to assess severity of behavioural symptoms. The ACE-R was repeated annually at follow-up clinical appointments for up to 5-years. A greater ACE-R scores represents a better cognitive performance whereas greater CBI-R scores represent more severe behavioural symptoms.

### Blood sample collection and processing

A standard venipuncture protocol was used to collect blood samples, with serum collected in serum separation tubes. Collected samples were centrifuged to isolate serum, aliquoted and stored at −70°C to −80°C. Serum samples were analysed with the NULISAseq inflammation panel 250 (Alamar Biosciences) for simultaneous quantification of 250 proteins with attomolar sensitivity to fg/mL units, as previously described (25). These proteins are associated with inflammatory and immune processes and include a range of interleukins, chemokines, and complement proteins.

### Post mortem processing and quantification

For the 10 individuals who donated their brain, the death-to-formalin post mortem interval was a mean of 64.1 hours (±12.4 hours) (median 64 hours, range 39-83 hours). Brain tissue was formalin-fixed paraffin-embedded (FFPE) and stored at the Cambridge Brain Bank prior to further processing. FFPE blocks were sampled in 15μm sections from cortical BA regions: BA1/2/3 (jointly), BA4, BA6, BA7, BA17/18, BA21/22, and BA46.

DAB (3,3’-diaminobenzidine) immunohistochemistry was performed to quantify the CD68-positive microglial load as described previously (12, 13).

An Aperio AT2 whole-slide scanner (Leica) at ×40 magnification was used to acquire whole-slide images, with full-resolution images processed in Halo (Indica Labs). A tissue classifier (DenseNet V2, Indica Labs) was trained with manual annotations to differentiate between grey and white matter while excluding non-tissue areas, staining artefacts, and meningeal tissue. CD68+ stain area in grey and white matter were quantified colourimetrically, resulting in a percentage of total tissue that was CD68-positive between grey and white compartments.

### Statistical analysis

R version 4.5.0 (R Core Team) was used for all statistical analyses.

Age, years of education, ACE-R scores, CBI-R scores, and WMHs volume were compared between patients with FTD and controls using Mann-Whitney U tests, while a Chi-square test was used to compare sex.

Q plots and Shapiro-Wilk tests were employed to test for normality of TSPO PET data. The tests revealed that normality was violated, therefore non-parametric tests were used. Cooks distance was also used to test models for statistical outliers.

Differences in global and regional TSPO BP_ND_ values between patients with FTD and controls were assessed with Mann-Whitney U tests while Wilcoxon signed-rank tests were used to assess grey and white matter differences. To determine whether the difference in the proportion of grey/white matter regions that were significantly different between FTD and control groups was significant, a Chi-square test with Yates correction was performed. Due to the small sample size and low expected frequencies, a two-sided Fisher’s exact test was also performed. These tests were also performed to assess the difference in the proportion of brain regions that had greater TSPO BP_ND_ in either grey or white matter regions within the FTD and control groups separately.

A linear model for microarray and RNA-seq data (LIMMA model) was used to compare the differential protein expression between the FTD and control groups. A log_2_ fold change cutoff of 1 (equivalent to a doubling of measured concentration) and an adjusted p-value cutoff of 0.05 was applied to assess FTD vs control differences in the 250 inflammatory proteins measured.

Principal component analyses (PCA) were run on regional TSPO BP_ND_ values and on upregulated inflammatory proteins to reduce the dimensionality of the data and identify data-driven patterns of TSPO binding and inflammatory proteins. Bartlett’s test for sphericity was applied to test the null hypothesis that there was no collinearity between the variables included in the PCA and to verify that a data-reduction technique can compress the data in a meaningful way. The number of principal components (PCs) to be retained was defined by: (i) components with eigenvalues higher than one (Kaiser criterion); (ii) explained variance of >10%; and (iii) scree plot review of the ‘break’ or ‘elbow’ (Cattell criterion). Linear mixed effects models (value ∼ PC * diagnosis + age + sex + years of education + WMHs volume + (1|ID)) and post-hoc estimated marginal means were run to evaluate differences in PCs between FTD and control groups.

To account for influential data points, robust linear regression (Huber M-estimation with R package “MASS::rlmwas”, and coefficient inference via Wald z-tests on the M-estimates with R package “lmtest::coeftest”) was used to evaluate the association between TSPO binding, PCs, and neuropsychological assessment scores. Age, sex, years of education, and volume of WMHs were included in models as covariates. Where multiple correlations were considered (e.g. including multiple brain regions, serum proteins, etc.), Spearman rank correlation was used. Following Spearman correlation between regional TSPO BP_ND_ and neuropsychological assessment scores, we compared to distributions of regional correlation across the grey and white matter. TSPO BP_ND_ by neuropsychological assessment score Spearman’s rank correlation coefficients (ρ) were Fisher’s r-to-z transformed and then compared with a two-sided paired Wilcoxon signed-rank test.

To assess whether the regional pattern of grey-vs-white matter microglial differences observed with TSPO PET was preserved at post mortem, we calculated a grey-vs-white matter contrast (absolute grey matter value minus absolute white matter value) for each participant and each Brodmann area region (BA1/2/3, BA4, BA6, BA7, BA17/18, BA21/22, BA46). This grey minus white matter contrast was performed separately for the two modalities to account for differences in scales. For each participant individually, the 7 regional TSPO PET grey-vs-white matter contrasts were correlated with the 7 post-mortem CD68 contrasts using Spearman correlation. To pool these results across the 10 participants, individual-level correlations were converted to Fisher z values, and their means were tested against zero with a one-sample t-test. Permutation testing (2000 permutations) through shuffling region labels of the post-mortem contrasts within each individual was performed to confirm or deny robustness of results. Pooled correlations are reported as the back-transformed mean Fisher z with 95% confidence intervals. Lastly, all regional PET and post-mortem CD86 measurements, regardless of grey or white matter tissue type, were correlated between TSPO PET and CD68 modalities to further scrutinise the grey-vs-white matter separation.

All statistical tests with multiple comparisons were corrected using false discovery rate (FDR) and inferred p-values are reported both uncorrected (p) and corrected (p-FDR).

## Results

### Participants

Participant demographics are outlined in table 1. Patient and control groups were matched for age, sex, years of education and volume of WMHs, but differed on ACE-R scores, with people with FTD performing significantly worse than controls on cognitive tasks.

**Table 1:** Participant demographics.

|  | **Controls** | **FTD** | ***FTD subtypes*** |  |  | **CN-FTD difference (p-value)** |
|  |  |  | ***bvFTD*** | ***nfvPPA*** | ***svPPA*** |  |
|---|---|---|---|---|---|---|
| **n** | **15** | **27** | *9* | *9* | *9* | **-** |
| **Age, mean (±SD)** | **70 (±6.5)** | **66.2 (±8.8)** | *60.1 (±8.3)* | *72.7 (±7.0)* | *66.0 (±6.0)* | *0.168 ^* |
| **Sex (M:F)** | **7:8** | **15:12** | *5:4* | *3:6* | *7:2* | *0.580<sup>†</sup>* |
| **Years of education, mean (±SD)** | **14.4 (±2.7)** | **13.0 (±3.1)** | *11.7 (±3.5)* | *11.9 (±1.7)* | *15.6 (±2.0)* | *0.235 ^* |
| **ACE-R, mean (±SD)** | **94 (±4.4)** | **63.7 (±21.6)** | *51.0 (±23.6)* | *80.6 (±6.7)* | *59.7 (±18.5)* | ***<0.001 ^*** |
| **CBI-R, mean (±SD)** | **-** | **53.4 (±40.5)** | *87.6 (±37.2)* | *22.8 (±18.1)* | *49.8 (±33.0)* | *-* |
| **WMHs volume (mL), mean (±SD)** | **1.97 (±1.25)** | **2.30 (±2.56)** | *2.12 (±3.32)* | *2.99 (±2.70)* | *1.78 (±1.64)* | *0.503 ^* |
| **NULISA (n)** | **14** | **20** | *8* | *6* | *6* | *-* |
| **Post mortem (n)** | **-** | **10** | *3* | *4* | *3* | *-* |

*Abbreviations: ACE-R=Addenbrooke’s cognitive examination revised; CBI-R=Cambridge behavioural inventory revised; CN=control; F=female; FTD=frontotemporal dementia; bvFTD=behavioural variant frontotemporal dementia; M=male; nfvPPA=non-fluent primary progressive aphasia; SD=standard deviation; svPPA=semantic variant primary progressive aphasia; WMHs=white matter hyperintensities. ^=Mann-Whitney U test, <sup>†</sup>=Chi-square test.*

### TSPO binding in white matter is greater than in grey matter and is elevated in FTD

Paired Wilcoxon signed-rank tests demonstrated that the whole cortex average white matter TSPO BP_ND_ was greater than the whole cortex average grey matter TSPO BP_ND_ in controls (p=0.0012, p-FDR=0.002) and in people with FTD (p<0.001, p-FDR<0.001). While there was no difference in whole cortex average grey matter TSPO binding between FTD and control groups (p=0.468), independent Mann-Whitney U tests found that whole cortex average white matter binding trended higher in FTD than in controls (p=0.054, p-FDR=0.0728) (Figure 1A).

**Figure 1:**
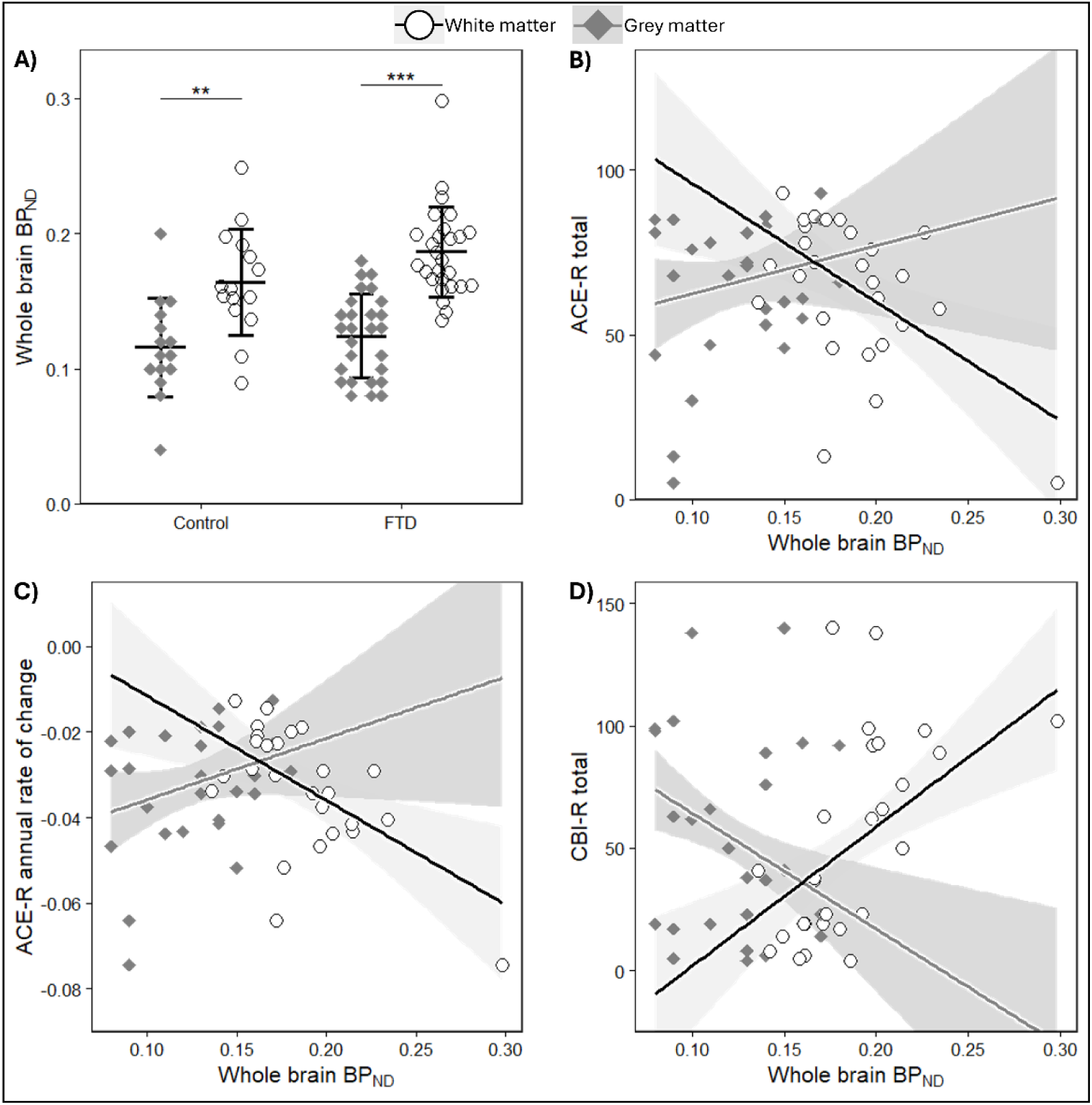
Whole cortex BP_ND_ and association with neuropsychological assessment scores. A) Comparison of grey and white matter BP_ND_ across the whole cortex using paired Wilcoxon signed-rank tests demonstrated significantly elevated TSPO PET binding in white matter in both patients with FTD and controls. B) Robust linear regressions found greater cortex BP_ND_ levels in white matter associated with worse cognitive performance at cross section and C) a greater decrease in cognitive performance over time. D) Greater cortex BP_ND_ levels in white matter associated with a greater severity of behavioural symptoms while, in contrast, cortical brain BP_ND_ in grey matter was associated with less severe behavioural symptoms, as revealed by robust linear regression. **p<0.01, ***p<0.001. *Abbreviations: ACE-R=Addenbrooke’s cognitive examination revised; BPND=non-displaceable binding potential; CBI-R=Cambridge behavioural inventory revised; CN=controls; FTD=frontotemporal dementia; GM=grey matter; TSPO=Translocator protein; WM=white matter*.

As FTD primarily affects frontotemporal brain regions, we next explored grey and white matter TSPO binding at a regional level. In participants with FTD, 10/23 (43.5%) brain regions showed greater BP_ND_ in white matter compared to the corresponding regional grey matter (p-FDR<0.05, regions: superior frontal lobe, inferior frontal lobe, posterior orbital lobe, medial orbital lobe, lateral orbital lobe, superior temporal lobe (posterior), insula, rostral cingulate, posterior cingulate, lingual lobe, cuneus, lateral remainder of the occipital lobe), while 5/23 (21.7%) regions showed greater BP_ND_ in grey matter (p-FDR<0.05, regions: middle frontal lobe, superior parietal lobe, inferiolateral remainder of the parietal lobe, precentral, and postcentral regions). Chi-squared (with Yates correction) and Fisher’s exact tests demonstrated that the proportion of regions with elevated BP_ND_ did not differ between grey and white matter in the FTD group (X^2^=1.58 p=0.208, OR=2.70, p=0.208).

In controls participants, 4/23 (17.4%) regions had greater BP_ND_ in white matter (p-FDR<0.05, regions: insula, cingulate (rostral), lingual lobe, cuneus), while 6/23 (26.1%) of regions showed greater BP_ND_ in grey matter (p-FDR<0.05, regions: middle frontal lobe, superior parietal lobe, inferiolateral remainder of the parietal lobe, cingulate (anterior), precentral, and postcentral regions). The proportion of regions with elevated BP_ND_ did not differ between grey and white matter in the CN group (X^2^=1.28 p=0.721, OR=0.60, p=0.722).

In white matter, 10/23 (43.5%) brain regions had greater BP_ND_ in the FTD group compared to controls (p-FDR<0.05, regions: superior frontal lobe, middle frontal lobe, inferior frontal lobe, anterior orbital lobe, posterior orbital lobe, medial orbital lobe, anterior temporal lobe (medial), anterior temporal lobe (lateral), middle and inferior temporal lobe, insula), while in grey matter, 1/23 (4.3%) regions showed greater BP_ND_ in the FTD group (p-FDR<0.05, region: middle and inferior temporal lobe) (Figure 2). The proportion of regions that had significantly greater BP_ND_ in FTD compared to controls was greater in white matter compared to in grey (X^2^=7.64 p=0.006, OR=15.9, p=0.004).

**Figure 2:**
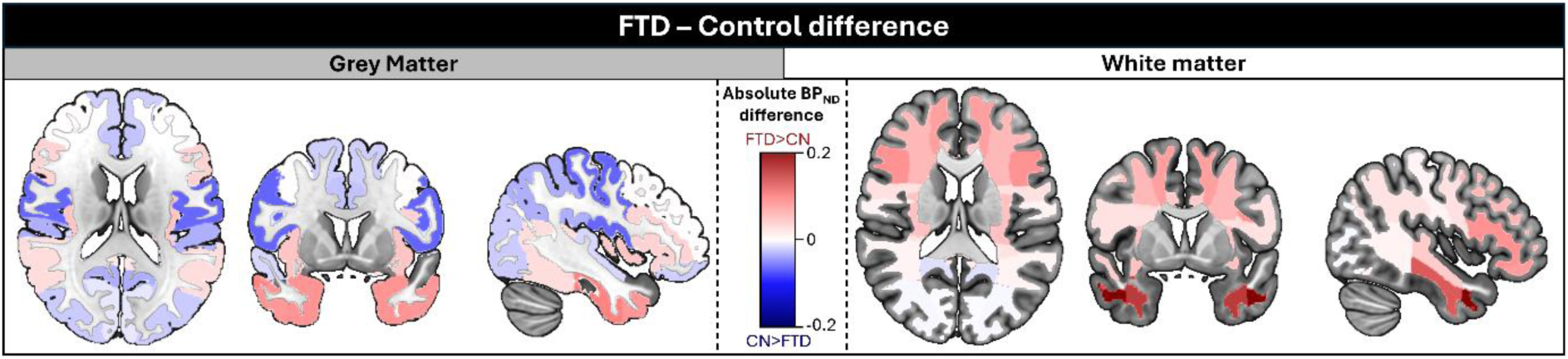
Comparisons of regional TSPO BP_ND_. Mann-Whitney U tests comparing patients with FTD and controls showed that 10/23 brain regions and 1/23 brain regions had greater TSPO BP_ND_ in the FTD group in white and grey matter, respectively (p-FDR<0.05). Yates corrected chi-square and Fisher’s exact tests found that the proportion of regions that had significantly greater TSPO BP_ND_ in FTD compared to controls was greater in white matter compared to in grey. *Abbreviations: BP_ND_=non-displaceable binding potential; CN=controls; FTD=frontotemporal dementia; GM=grey matter; TSPO=translocator protein; WM=white matter*.

Boxplots demonstrating which regions were significantly different between groups can be found in supplementary figure 1.

### White matter TSPO PET binding correlates strongly with clinical assessment scores

Robust linear regressions assessed the association between neuropsychological assessment scores and the interaction between BP_ND_ and tissue type (assessment score ∼ BP_ND_ * tissue type + age + sex + years of education + WMHs volume). When evaluating total ACE-R score, the whole cortex average grey and white matter slopes were significantly different (b=-507.13, SE=168.95, z=-3.00, p=0.003). Individually, greater whole cortex white matter BP_ND_ was associated worse cognitive performance (simple slope b=-360.34, SE=113.90, z=-3.16, p=0.002), while whole cortex grey matter BP_ND_ did not show a statistically significant relationship with cognition (simple slope b=146.79, SE=125.46, z=1.17, p=0.242) (Figure 1B).

When assessing the annual rate of change in ACE-R score, the whole cortex average grey and white matter slopes were significantly different (b=-0.388, SE=0.110, z=-3.532, p<0.001). Greater whole cortex white matter BP_ND_ was associated a greater cognitive decline (simple slope b=-0.244, SE=0.073, z=-3.337, p=0.001), while whole cortex grey matter BP_ND_ did not correlate with cognitive changes (simple slope b=0.143, SE=0.082, z=1.754, p=0.079) (Figure 1C).

The severity of behavioural symptoms, assessed with the CBI-R, showed a differential association with whole cortex grey and white matter BP_ND_ (b=1043.921, SE=305.931, z=3.412, p<0.001), with greater white matter BP_ND_ associated with more severe behavioural symptoms (simple slope b=569.754, SE=206.246, z=2.763, p=0.006). Contrastingly lower grey matter BP_ND_ associated with more severe behavioural symptoms (simple slope b=-474.167, SE=227.172, z=-2.087, p=0.037) (Figure 1D).

Based on previous literature and our initial findings that TSPO BP_ND_ was greater in frontotemporal regions and the insula in patients with FTD compared to controls, when exploring the correlation of BP_ND_ with cognitive and behavioural symptom severity in patients, we focused on these regions only. Spearman correlation found that elevated BP_ND_ in 7 white matter regions and 1 grey matter region correlated with poorer cognitive performance, as measured with total ACE-R score (p<0.05), however, following correction for multiple comparisons, only 2 white matter regions remained significant (p-FDR<0.05, regions: posterior orbital lobe, anterior temporal lobe (lateral) (Figure 3A, supplementary figure 2). When comparing the distribution of Spearman ρ values between tissue types, we found that the pooled regional correlation coefficients between BP_ND_ and total ACE-R score were significantly different between grey and white matter (p<0.001) (Figure 3A).

**Figure 3:**
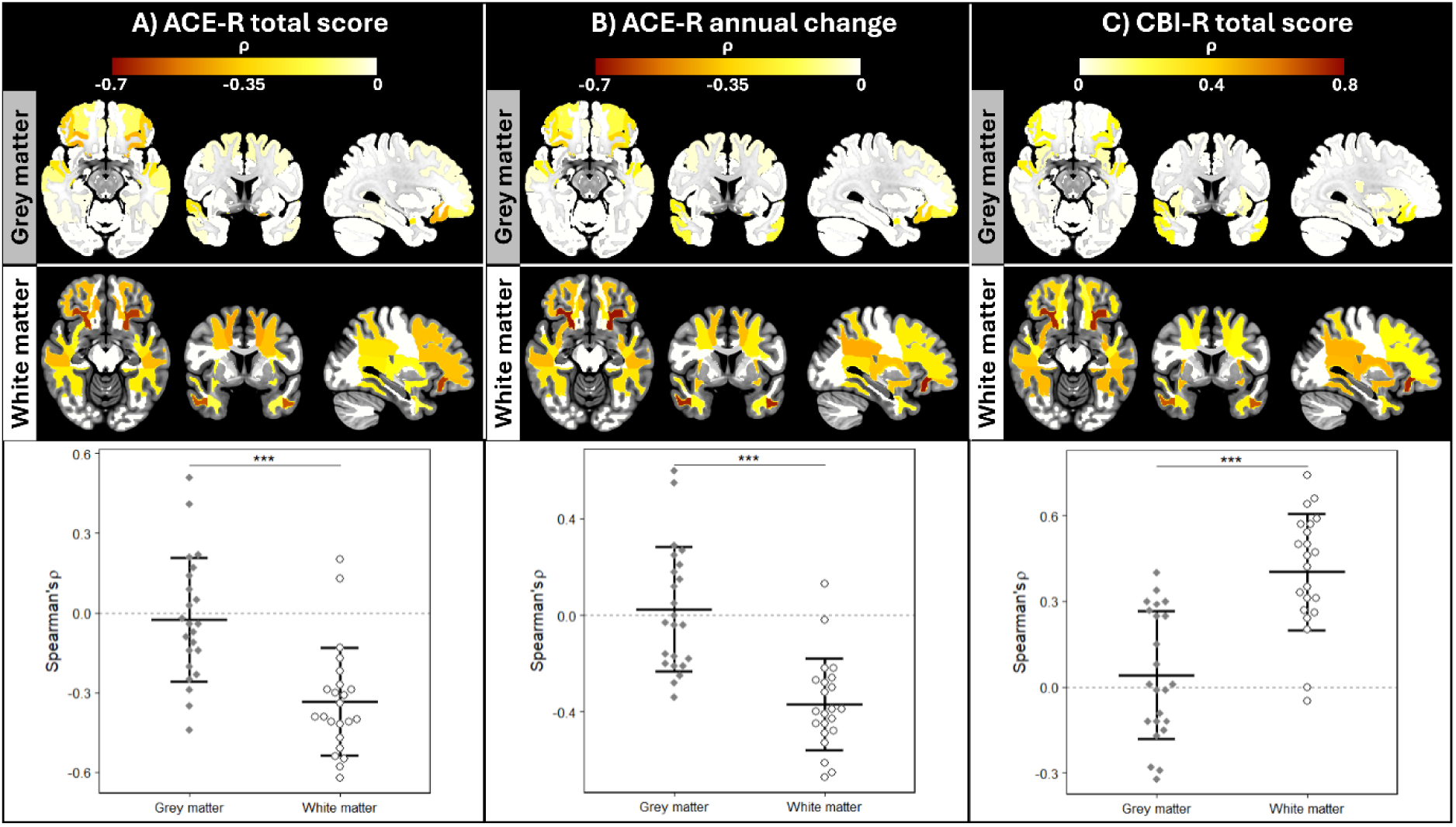
Correlations between regional TSPO BP_ND_ and cognitive/behavioural assessment scores. Regional Spearman correlations between white or grey matter TSPO BP_ND_ and A) ACE-R total score, B) ACE-R annual change, and C) CBI-R score demonstrated that white matter TSPO BP_ND_ had a stronger relationship with A) cognition, B) cognitive decline, and C) behavioural symptoms throughout the brain, particularly in frontotemporal regions and the insular cortex. Comparing pooled correlation coefficients (Fisher’s r-to-z transformed Spearman ρ) with h a two-sided paired Wilcoxon signed-rank test showed that the distribution of correlations were significantly different between grey and white matter regions. ***p<0.001 *Abbreviations: ACE-R=Addenbrooke’s cognitive examination revised; BP_ND_=non-displaceable binding potential; CBI-R=Cambridge behavioural inventory revised; TSPO=translocator protein*.

Increased BP_ND_ in 7 white matter regions correlated with an annual decline in total ACE-R score (p<0.05), however, only 2 regions remained significant following corrections (p-FDR<0.05, regions: posterior orbital lobe, anterior temporal lobe (lateral) (Figure 3B, supplementary figure 2). The pooled regional correlations between BP_ND_ and the annual decline in total ACE-R score were significantly different between grey and white matter (p<0.001) (Figure 3B).

Increased BP_ND_ in 7 white matter regions correlated with more severe behavioural symptoms, as measured with total CBI-R score (p<0.05), however, only 2 of these regions remained significant following corrections (p-FDR<0.05, regions: posterior orbital lobe, anterior temporal lobe (lateral) (Figure 3C, supplementary figure 2). The pooled regional correlations between BP_ND_ and total CBI-R score were significantly different between grey and white matter (p<0.001) (Figure 3C).

### The white-grey matter TSPO PET pattern is reflected at post mortem evaluation

When comparing the distributions of ante mortem TSPO BP_ND_ and post-mortem CD68 positive tissue between grey and white matter in the same regions within the same 10 individuals, the patterns were strikingly similar (Figure 4).

**Figure 4:**
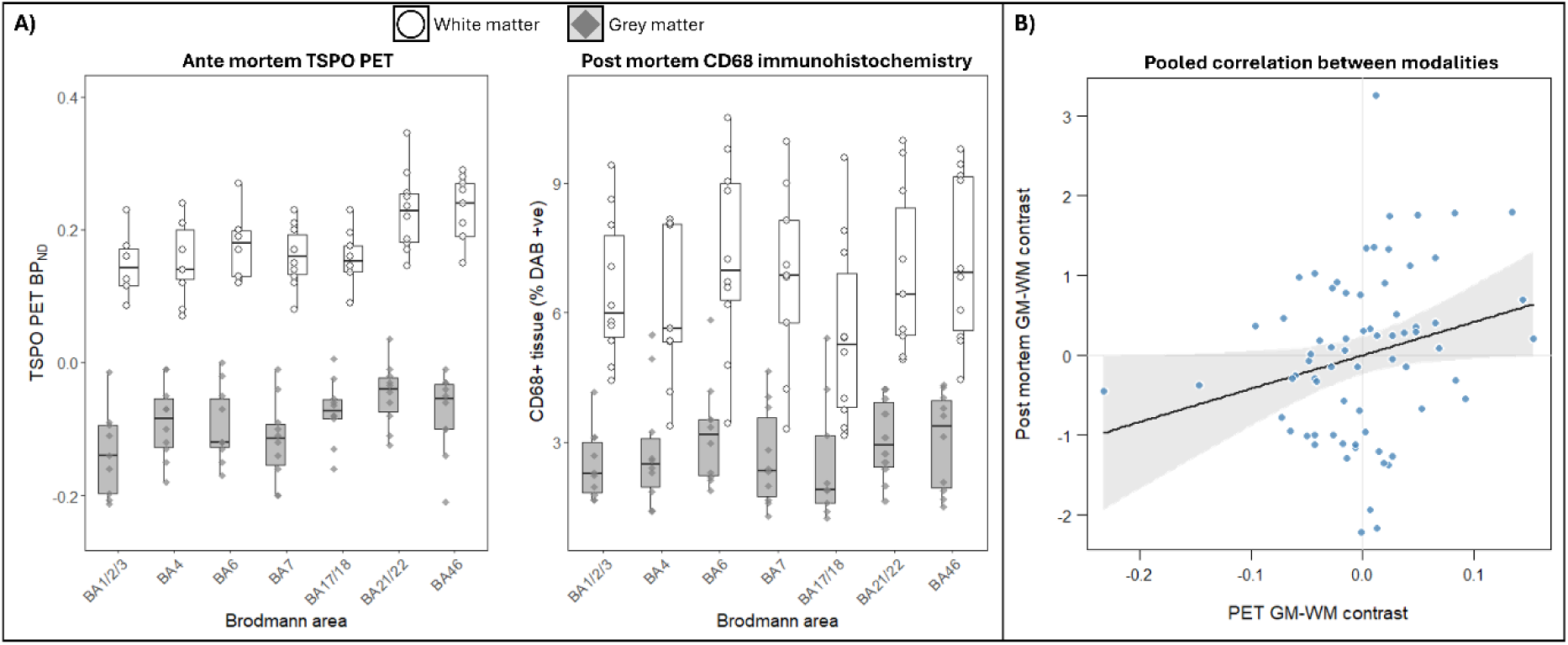
Comparison of TSPO PET and post mortem measures. Within the same Brodmann areas, the grey-vs-white matter contrasts of the PET (BP_ND_) and the post mortem (CD68-positive tissue) modalities were positively correlated, as assessed with a pooled Spearman correlation, a one-sample t-test of Fisher z converted values against zero, and permutation testing. Furthermore, there was a consistent overall separation between grey and white matter values between the two modalities as assessed with Spearman correlation. *Abbreviations: BA=Brodmann area; BP_ND_=non-displaceable binding potential; GM=grey matter; TSPO=translocator protein; WM=white matter*.

When combining the correlations within individuals, the pooled regional patterns of grey-vs-white matter contrasts were positively correlated between TSPO binding and post-mortem CD68 measures, with permutation testing confirming the robustness of this test (pooled Spearman r=0.37, 95% CI: 0.07-0.60; one-sample t-test on Fisher-z values, t(9)=3.10, p=0.006; permutation p=0.008) (Figure 4).

When all regional values, regardless of being acquired from grey or white matter, were considered together, the correspondence between modalities was strong (pooled Spearman r=0.75, 95% CI:0.66-0.82; t(9)=16.2, p<0.001). This, however, reflected the consistent overall separation between grey and white matter values as opposed to the grey-vs-white matter contrast between TSPO binding and post-mortem CD68 modalities.

### Principal component analysis reveals brain-wide patterns of TSPO binding in grey and white matter

To further understand the brain-wide pattern of inflammation, we identified data-driven patterns of TSPO binding using a PCA. This was performed on white and grey matter regions separately. Supplementary figure 3 provides scree plots and loadings for all PCA’s.

Separately, both the grey and the white matter PCA identified positively loaded PC1’s, with PCs 2 and 3 showing differential loadings across the brain regions (Figure 5). PC1 scores of the white matter PCA were significantly greater in the FTD group compared to the control group (p<0.001) suggesting an overall increased TSPO BP_ND_ throughout the white matter in patients with FTD, with a particular elevation in frontal brain regions. Meanwhile, the PC2 scores of the grey matter PCA were significantly greater in FTD compared to controls (p=0.005), highlighting elevation in BP_ND_ insular and temporal grey matter regions in FTD.

**Figure 5:**
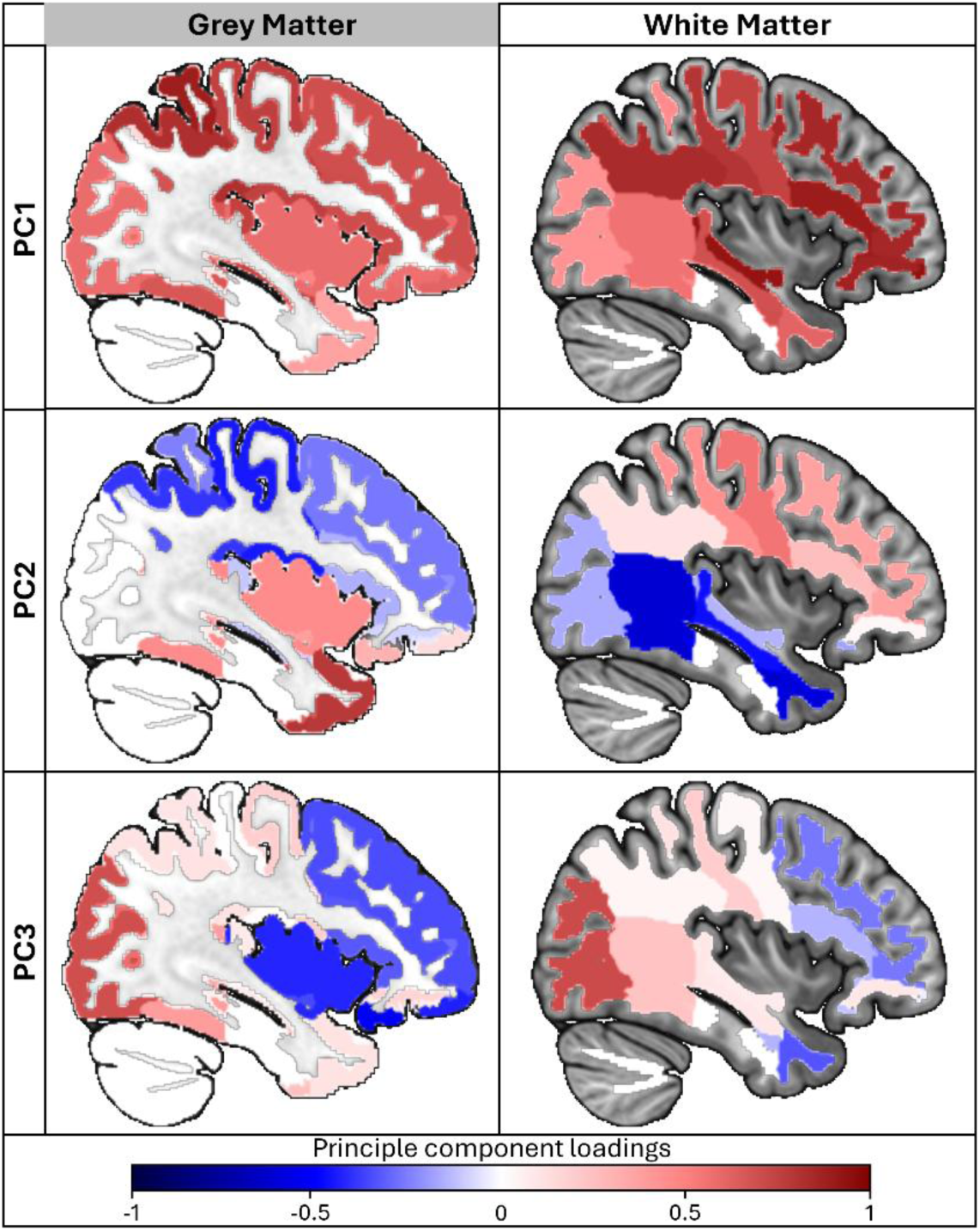
Principal component analysis of TSPO binding and relationship between principal components and neuropsychological assessment scores. PCA found different PC patterns of inflammation depending on tissue type included in the analysis. PC3 of grey matter regions, including greater loading of TSPO PET values in parietal and occipital regions and less in frontotemporal regions, with PC3 scores correlating with greater cognitive performance both cross sectionally and longitudinally, and more mild behavioural symptoms. PC1 scores of white matter regions, which reflected an overall inflammatory pattern throughout the white matter of the cotex, correlated with worse performance on cognitive assessments, at cross section and longitudinally, and worse behavioural symptoms. *Abbreviations: PC=principal component*; *TSPO=translocator protein*.

Robust linear regressions evaluated the association between PC scores and neuropsychological assessment scores in the group of patients with FTD. Total ACE-R score showed a negative relationship with white matter PC1 scores (b=-4.954, SE=1.019, t=-4.864, p-FDR<0.001), suggesting greater white matter BP_ND_ correlated with worse cognitive performance, and a positive association with grey matter PC3 scores (b=6.011, SE=2.195, t=2.739, p-FDR=0.045) suggesting greater grey matter BP_ND_ correlated with better cognitive performance. These findings are summarised in table 2.

**Table 2:** Robust linear regressions between TSPO binding principal component scores and neuropsychological assessment scores.

| **TSPO binding principal component** | **Assessment** | **Tissue** |  |
|  |  | **Grey Matter** | **White Matter** |
|---|---|---|---|
| **PC1** | ACE-R total | β=-0.006, p-FDR=0.997 | ***β=-4.954, p-FDR<0.001*** |
|  | ACE-R annual change | β=0.00, p-FDR=0.861 | ***β=-0.003, p-FDR<0.001*** |
|  | CBI-R total | β=-1.47, p-FDR=0.802 | ***β=7.304, p-FDR=0.002*** |
| **PC2** | ACE-R total | β=-1.571, p-FDR=0.832 | β=-1.077, p-FDR=0.832 |
|  | ACE-R annual change | β=0.00, p-FDR=0.895 | β=-0.002, p-FDR=0.425 |
|  | CBI-R total | β=-0.139, p-FDR=0.979 | β=2.988, p-FDR=0.735 |
| **PC3** | ACE-R total | ***β=6.011, p-FDR=0.045*** | β=5.932, p-FDR=0.094 |
|  | ACE-R annual change | ***β=0.004, p-FDR=0.018*** | β=0.003, p-FDR=0.285 |
|  | CBI-R total | ***β=-8.775, p-FDR=0.013*** | β=-7.539, p-FDR=0.362 |

*Abbreviations: ACE-R=Addenbrooke’s cognitive assessment revised; CBI-R=Cambridge behavioural inventory revised; TSPO=Translocator protein; PC=Principal component.*

Annual change in ACE-R score negatively associated with white matter PC1 scores (b=-0.003, SE=0.001, t=-4.737, p-FDR<0.001) (Table 2), suggesting an overall increased BP_ND_ throughout the brain at baseline correlated with a longitudinal decline in cognitive performance. Contrastingly, the annual change in ACE-R score positively associated with grey matter PC3 scores (b=0.004, SE=0.001, t=3.057, p-FDR=0.018) (Table 2).

Lastly, total CBI-R score positively associated with white matter PC1 scores (b=7.304, SE=1.794, t=4.070, p-FDR=0.002) (Table 2), suggesting elevated BP_ND_ in white matter correlates with worse behavioural symptoms. Meanwhile, total CBI-R score negatively associated with grey matter PC3 scores (b=-8.775, SE=2.835, t=3.095, p-FDR=0.0125) (Table 2).

### Blood-based inflammatory markers are upregulated in FTD, and are associated with central inflammatory patterns

When comparing the FTD and control groups with the NULISA inflammation panel, 11 inflammatory proteins were significantly upregulated in patients with FTD compared to controls (Figure 6). These proteins included myeloperoxidase (MPO), matrix metalloproteinase 8 (MMP-8), matrix metalloproteinase 9 (MMP-9), S100A12, oncostatin M (OSM), cardiotrophin 1 (CTF1), nicotinamide phosphoribosyltransferase (NAMPT), inhibitor of nuclear factor kappa B kinase regulatory subunit gamma (IKBKG), macrophage migration inhibitory factor (MIF), interleukin (IL)-4 and IL-18. No proteins were upregulated in controls compared to patients with FTD.

**Figure 6:**
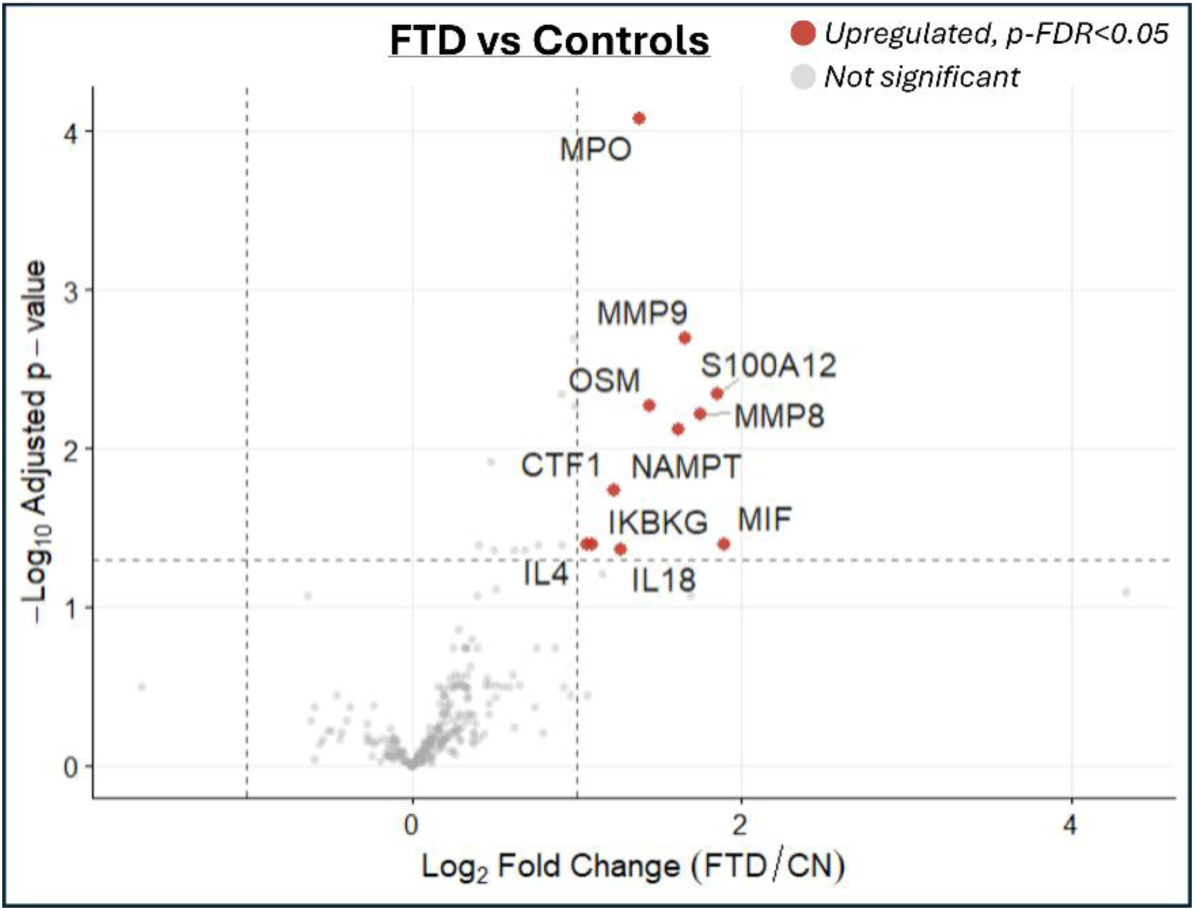
Assessment of serum inflammatory proteins. A LIMMA model was used to compare the differential protein expression between the FTD (n=20) and control (n=14) groups in serum samples. Eleven proteins were found to be upregulated in participants with FTD. *Abbreviations: CTF1=cardiotrophin 1; FTD=frontotemporal dementia; IKBKG=inhibitor of nuclear factor kappa B kinase regulatory subunit gamma; IL=interleukin; MIF=macrophage migration inhibitory factor; MMP=matrix metalloproteinase; MPO=myeloperoxidase; NAMPT=nicotinamide phosphoribosyltransferase; OSM=oncostatin M*.

Spearman correlation found that, in patients with FTD, elevated serum levels of CTF1 correlated with worse behavioural symptoms, as measured by the CBI-R, however, this association did not survive FDR correction.

Due to the multifaceted nature of the immune system and the high dimensionality of the data, a PCA was applied on the 11 upregulated proteins identified in the volcano plot (Figure 6). 2 PC’s were selected, with PC1 characterised by an all-cytokine inflammatory profile and PC2 loadings in two directions with 5 proteins positively loaded and 6 negatively loaded. PC1 explained 73.7% of the variance, while PC2 explained 12%. Supplementary figure 4 provides scree plots and loadings for the PCA.

The NULISA inflammatory panel PC1 could differentiate patients with FTD from controls, with the FTD group having higher PC1 scores (p<0.001). Spearman correlation found that the NULISA PC1 scores positively correlated with TSPO grey matter PC2 scores, and white matter PC1 scores (p-FDR<0.05), suggesting an immune crosstalk between the central and blood-based inflammatory profiles (Figure 7). Robust linear regression including an interaction term between NULISA and TSPO PCs found that NULISA PC2 scores and white matter PC2 scores could predict total CBI-R score (F=20.10, p-FDR=0.013). Models were corrected for age, sex, education, and WMHs volume.

**Figure 7:**
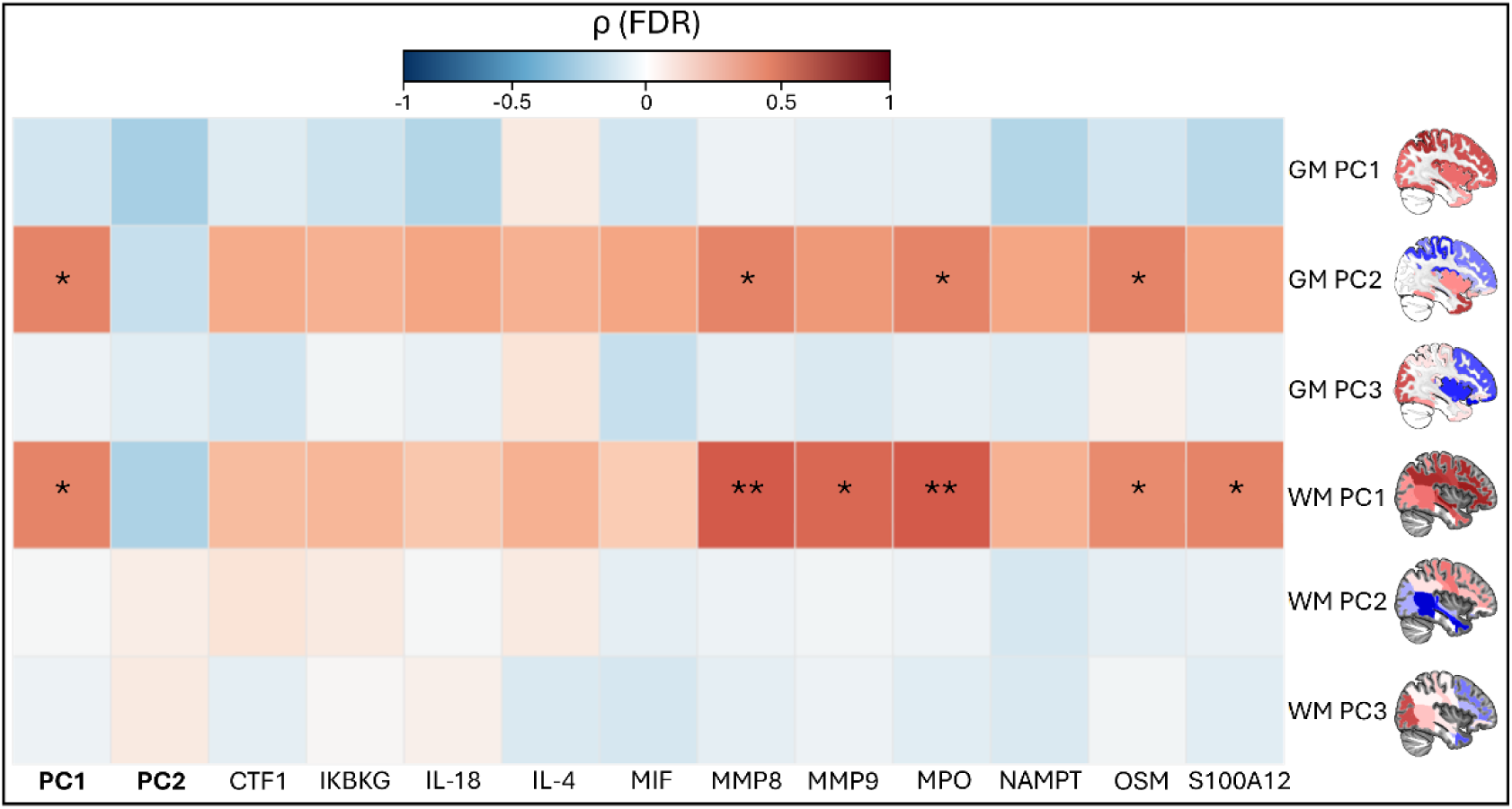
Correlation between TSPO binding principal components and serum inflammation profile. The association of TSPO PCs with NULISA PCs and individual proteins were evaluated with Spearman correlation. PC2 of TSPO binding grey matter regions (low grey matter frontoparietal loading, high grey matter temporal and insular loading) and PC1 of TSPO binding white matter regions (high loading throughout white matter) correlated positively with PC1 of the NULISA inflammation panel as well as several individual proteins. These associations are suggestive of a central-peripheral pro-inflammatory immune cross talk. *=p-FDR<0.05, **=p-FDR<0.01. *Abbreviations: BP_ND_=non-displaceable binding potential; PC=Principal component; TSPO=translocator protein*.

## Discussion

This study demonstrates that microglial based neuroinflammation in FTD is particularly elevated in white compared with grey matter, and that white matter-specific microglial burden is strongly associated with cognitive and behavioural changes in patients with FTD. In the same cohort, we show that the central white matter inflammatory changes are associated with a blood-based inflammatory signature and are reflected at post mortem. While previous TSPO PET imaging studies in neurodegenerative diseases typically focus on grey matter, or on larger combined grey and white matter regions of interest, here, we highlight the specific importance of white matter inflammatory changes in patients with FTD.

Post-mortem studies have described a greater abundance of microglia cells in white matter as compared to grey throughout the cortex, in the absence of any neurodegenerative disease (11). Using *in vivo* TSPO PET, which has a much lower resolution than post-mortem histological quantifications, we found the same differential topographical distribution of microglia in both the FTD and control groups (Figure 1A), who showed higher TSPO binding in white matter than in grey matter in most of the cortical regions. Interestingly, at a whole cortex level, we saw no difference in grey or white matter TSPO binding between the FTD and control groups. This replicates results seen in Alzheimer’s disease (26) and highlights the importance of exploring disease-specific brain regions. When exploring the differences in TSPO PET binding between patients with FTD and controls at a regional level, we saw a much larger difference in white than in grey matter, with 43.5% and 4.3% of regions being greater in FTD compared to controls, respectively (figure 2), further reinforcing region-specific disease changes.

Despite previous TSPO PET imaging studies overlooked specific white matter differences (6–9), this finding suggests that white matter-specific inflammatory changes may be an important factor in FTD. The post-mortem assessment, using CD68 DAB staining of a subset of 10 patients with FTD who underwent ante mortem TSPO PET, further reinforced the strong association between the TSPO binding measured with PET and the underlying biology, and revealed that the pattern of grey-vs-white matter neuroinflammation we saw *in vivo* is robust and consistent with post-mortem findings (Figure 4). A previous post-mortem study assessing TSPO-immunoreactivity in brain samples from patients with Alzheimer’s disease found a greater TSPO burden in white matter in patients compared to control samples, however found no difference in TSPO burden between the white and grey matter in either group (27). Furthermore, a study of post-mortem samples from 10 patients with primary progressive aphasia (PPA) (5 TDP-43 and 5 Alzheimer’s disease pathology) quantified microglia in grey and white matter with CD68 and human leukocyte antigen-D related staining. In all 10 patient samples, microglia were larger and more abundant in white matter compared to in grey, and there was regional specificity between the two pathology subtypes, with PPA-TDP-43 exhibiting more microglia in anterior frontotemporal white matter regions and PPA-Alzheimer’s disease exhibiting a greater abundance in posterior temporal and parietal white matter (28). Using CD68 immunohistochemistry, we have also recently demonstrated a greater microglial load in white compared to in grey matter throughout the brain in the same cohort of patients with FTD as assessed in this study (13). The greater abundance of microglia in white matter across post-mortem studies reinforces the rationale to explore TSPO binding in white matter specifically.

Whilst most clinical evaluations in the FTD field are aided by the assessment of cortical grey matter atrophy through clinical MRI examinations, it is understood that white matter changes occur very early on in the disease course (29). In the Genetic Frontotemporal dementia Initiative (GENFI) study cohort, structural grey matter (cortical) MRI imaging and cognitive changes have been observed 5-10 years before expected symptom onset (30) in adults carrying an FTD-related monogenic mutation. In these participants, white matter integrity loss was found up to 30 years before the expected onset of symptoms (19). Furthermore, diffusion tensor imaging studies demonstrate that changes in white matter fractional anisotropy are extensive and progressive in patients with FTD (31, 32), are more widespread than in patients with Alzheimer’s disease (16), and fractional anisotropy has been reported as among the most informative measures for measuring disease progression over time (31). This evidence altogether highlights the importance of white matter changes in the pathophysiology of FTD and the potential for targeted intervention. Our findings also highlight that measuring certain tissue specific changes in TSPO PET binding may be strong enough to aid in a visual read approach for use in future clinical trials. Although previous studies and our findings implicate white matter alterations in FTD, the mechanisms underlying these changes remain uncertain. One possibility is that elevated white matter TSPO binding reflects a microglial response to myelin damage. In progressive multiple sclerosis, TSPO binding measured with [^11^C]PBR28 correlates with MRI measures of demyelination in normal-appearing white matter free from lesions (33), consistent with a potential relationship between TSPO expression and myelin injury or clearance. Similarly, Garland and colleagues linked microglial TSPO to a phagocytic phenotype in post-mortem tissue from patients with Alzheimer’s disease (34), which we have recently also demonstrated in patients with FTD (13). These observations raise the possibility that the elevated white matter TSPO binding in our FTD cohort reflects, at least in part, phagocytic microglia responding to myelin degeneration. This interpretation is supported by post-mortem evidence of a greater burden of phagocytic and antigen-presenting microglia in white than in grey matter (35), However, these associations do not establish whether microglial responses contribute to myelin injury, arise in response to it, or both.

A complementary explanation is that white matter inflammation develops downstream of pathology in connected grey matter regions. In this model, focal grey matter pathology could lead to axonal and myelin degeneration along connected white matter tracts, accompanied by a secondary microglial response. Evidence from other neurological conditions is consistent with inflammation extending beyond the primary site of injury. For example, following traumatic brain injury, elevated thalamic TSPO binding has been associated with damage to thalamocortical tracts many years after injury (36), while studies in amyotrophic lateral sclerosis have reported TSPO PET abnormalities beyond the motor cortex (37). In Alzheimer’s disease, a diaschisis-like mechanism has been suggested, with tau deposition resulting in hypoperfusion in distal cortical regions (38). More directly relevant to FTD, post-mortem studies of primary progressive aphasia have identified increased microglial burden in white matter associated with affected, atrophied cortical regions relative to corresponding contralateral regions (28). Together, these observations suggest that the elevated white matter TSPO binding in FTD may reflect both local responses to tissue injury and secondary changes within affected neural networks. Disruption of these networks could provide a link between white matter TSPO binding and the poorer cognitive performance and greater behavioural impairment observed in our cohort, although the direction and causal basis of these associations remain unresolved.

Across global analyses (Figure 1), regional analyses (Figure 3), and a PCA-derived whole-cortex spatial pattern (Figure 5), higher white matter TSPO BP_ND_ was associated with poorer cognition, greater longitudinal cognitive decline, and more severe behavioural symptoms, assessed using the ACE-R and CBI-R. We previously showed that TSPO binding in a frontal region encompassing both grey and white matter predicted cognitive decline in FTD (10), while studies in Alzheimer’s disease have also linked TSPO binding to poorer cognitive performance (39–42). Our present findings extend these observations by suggesting that TSPO binding in white matter is the principal contributor to the clinical associations observed in our cohort. These findings are consistent with evidence from large cohorts linking reduced white matter integrity to poor cognition (43) and subsequent cognitive decline (44). Similarly, in patients with multiple sclerosis, elevated TSPO binding in normal-appearing white matter predicts subsequent decline in information processing speed, visual scanning, attention, and memory (45), as well as disease progression independent of relapses (15). Together, these observations support a potential role for white matter inflammatory processes in cognitive and behavioural impairment in FTD.

WMHs represent another potential contributor to these clinical associations. Peripheral inflammation has been associated with WMHs in healthy individuals (46) and WMHs volume is strongly associated with the presence of neuropsychiatric symptoms in patients with MCI and AD (47). However, all our statistical models included WMH volume as a covariate, and its contribution was not significant. The associations between the white matter TSPO binding and clinical outcomes therefore persisted after accounting for measured WMHs burden, suggesting that they are not explained solely by this marker of white matter pathology.

Finally, several serum inflammatory proteins were elevated in patients with FTD compared with controls, consistent with altered immune activity. These findings extend previous reports of increased circulating cytokines and chemokines in FTD and their associations with brain inflammation, atrophy, clinical impairment, and survival (48–51). Notably, the elevated proteins included MPO, MMP8, MMP9, and S100A12, suggesting a component of myeloid, particularly neutrophil-associated, inflammatory activity. MPO participates in oxidative inflammatory responses, MMP8 and MMP9 contribute to extracellular matrix remodelling, and S100A12 acts as a pro-inflammatory mediator (52–54). The serum inflammatory profile was positively associated with white matter TSPO PC1, representing broadly elevated binding across white, and grey matter TSPO PC2, representing a contrast between insular-temporal and frontoparietal regions. At the individual-protein level, associations with white matter PC1 remained significant for MMP8, MMP9, MPO, OSM, and S100A12, whereas associations with grey matter PC2 remained significant for MMP8, MMP9, and MPO. This pattern suggests that circulating inflammatory proteins are related to central TSPO binding, with more consistent associations across individual proteins in white matter than in grey. Human evidence linking blood-based inflammatory markers to TSPO binding remains mixed. Studies in Alzheimer’s disease and mild cognitive impairment have reported both positive and absent associations (55–57), while associations were not observed in Parkinson’s disease and dementia with Lewy bodies cohorts (57, 58). Associations between circulating leukocyte counts and brain TSPO binding have also been reported in healthy individuals (59). In patients with FTD, we have shown previously that a more proinflammatory cytokine profile in blood correlates with a stronger TSPO PET signal in the frontal lobe and brainstem (50). Our findings here extend this literature to FTD and highlight the importance of examining white matter separately when assessing relationships between peripheral inflammation and central TSPO binding.

The association between microglial activation (indexed by TSPO PET) and blood-based inflammatory signatures may be influenced by blood-brain barrier function and the pre-existing state of central immune cells (60, 61). Recent evidence links greater peripheral inflammation to reduced blood-to-brain influx of TSPO tracers, highlighting tracer delivery as an additional consideration when interpreting peripheral-central marker associations (62). This finding concerns tracer transport rather than directly demonstrating an effect on the binding measure used in our study.

This study has several limitations. The cross-sectional nature of the TSPO PET imaging performed in this study means that only a “snapshot” of central nervous system inflammatory changes was measured. White matter changes can occur up to 30-years before the onset of symptoms, therefore, to fully understand the dynamic inflammatory process in the brain, longitudinal TSPO PET assessments would be required. Furthermore, despite finding statistically significant results, the relatively modest sample size of this study may limit their interpretation. However, we mitigated this applying complementary analytic approaches, which converged to the same results and conclusions. With white matter tracts in humans being very heterogeneous anatomically, using an atlas-based quantification approach in a modest sized group of participants could lead to a partial characterisation of inflammatory changes in white matter. Further heterogeneity lies within our patient group, with the majority of patients receiving a clinical diagnosis and only 10 receiving a neuropathological diagnosis. Lastly, we acknowledge that in the brain TSPO is not solely expressed by microglia, with astrocytes and endothelial cells also expressing the protein at lower extent. Recent findings, however, from our group and others suggest that the TSPO signal is predominantly reflective of a phagocytic microglial phenotype (12, 13, 34).

## Conclusions

This study has shown that microglial-based neuroinflammation in FTD is elevated in white compared to grey matter, and white matter-specific microglial burden is associated with cognitive and behavioural deficits in patients with FTD. These white matter inflammatory changes are associated with blood immune signatures and post-mortem evidence of white matter microglial activation. We highlight the importance of microglial reactivity as a correlate, and possible determinant of, disease progression in FTD. Targeting neuroinflammation in white matter with therapeutic strategies may hold potential for slowing disease and reducing cognitive symptoms of FTD.

## List of abbreviations

ACE-R: Addenbrooke’s Cognitive Examination revised
BA: Brodmann area
BP_ND_: non-displaceable binding potential
bvFTD: behavioural variant FTD
CBI-R: Cambridge Behavioural Inventory revised
CSF: cerebrospinal fluid
CTF1: cardiotrophin 1
DAB: 3,3’-diaminobenzidine
FDR: false discovery rate
FFPE: formalin-fixed paraffin-embedded
FLAIR: fluid-attenuated inversion recovery
FTD: frontotemporal dementia
FTLD: frontotemporal lobar degeneration
IKBKG: inhibitor of nuclear factor kappa B kinase regulatory subunit gamma
IL: interleukin
MIF: macrophage migration inhibitory factor
MMP-8: matrix metalloproteinase 8
MMP-9: matrix metalloproteinase 9
MPO: myeloperoxidase
MRI: magnetic resonance imaging
NAMPT: nicotinamide phosphoribosyltransferase
nfvPPA: non-fluent primary progressive aphasia
OSM: oncostatin M
PC: principal component
PCA: principal component analysis
PET: Positron emission tomography
PPA: primary progressive aphasia
svPPA: semantic variant primary progressive aphasia
T1w: T1-weighted
TDP-43: TAR DNA-binding protein 43
TSPO: translocator protein
WMHs: white matter hyperintensities

## Declarations

### Ethics approval and consent to participate

The study protocol was approved by the National Research Ethics Service’s East of England − Cambridge Central Committee (Reference: 13/EE/0104) and the UK Administration of Radioactive Substances Advisory Committee. Written informed consent was obtained from all participants before participation in the study. The study was conducted in accordance with the Declaration of Helsinki.

### Consent for publication

Not applicable

### Availability of data and materials

The datasets used and analysed during the current study are available from the corresponding author on reasonable request

### Competing interests

Unrelated to this work, M.M. has acted as a consultant for Astex Pharmaceuticals.

### Funding

This study was co-funded by Race Against Dementia Alzheimer’s Research UK (ARUK-RADF2021A-010); the Dementias Platform UK and Medical Research Council (MC_UU_00030/14; MR/T033371/1); Alzheimer’s Research UK PhD Scholarship (ARUK-PhD2023-018); the Wellcome trust (220258); the Cambridge University Centre for Parkinson-Plus (RG95450); the National Institute for Health Research (NIHR) Cambridge Biomedical Research Centre (NIHR203312: the views expressed are those of the authors and not necessarily those of the NIHR or the Department of Health and Social Care). This work is also supported by the UK Dementia Research Institute through UK DRI ltd, principally funded by the Medical Research Council.

### Authors’ contributions

HC and MM designed and conceptualised the study. HC, PSJ, TDF, YTH, WRBJ, AH, HZ and MM were responsible for data collection, quantification, and quality control. TDF and YTH were responsible for PET data acquisition design, PET data quality control and kinetic analysis. DSV, KSJA, MGS and MM were responsible for the post mortem staining, quantification, and interpretation. HC, DSV, SNRC, MVS, NS, PSJ, EM, NF, MB, JTO, JBR, and MM contributed to data analysis and/or interpretation. HC wrote the initial draft of the paper. All authors edited and revised the paper.

## Acknowledgements

Not applicable

## Supplementary figures

**Supplementary figure 1:**
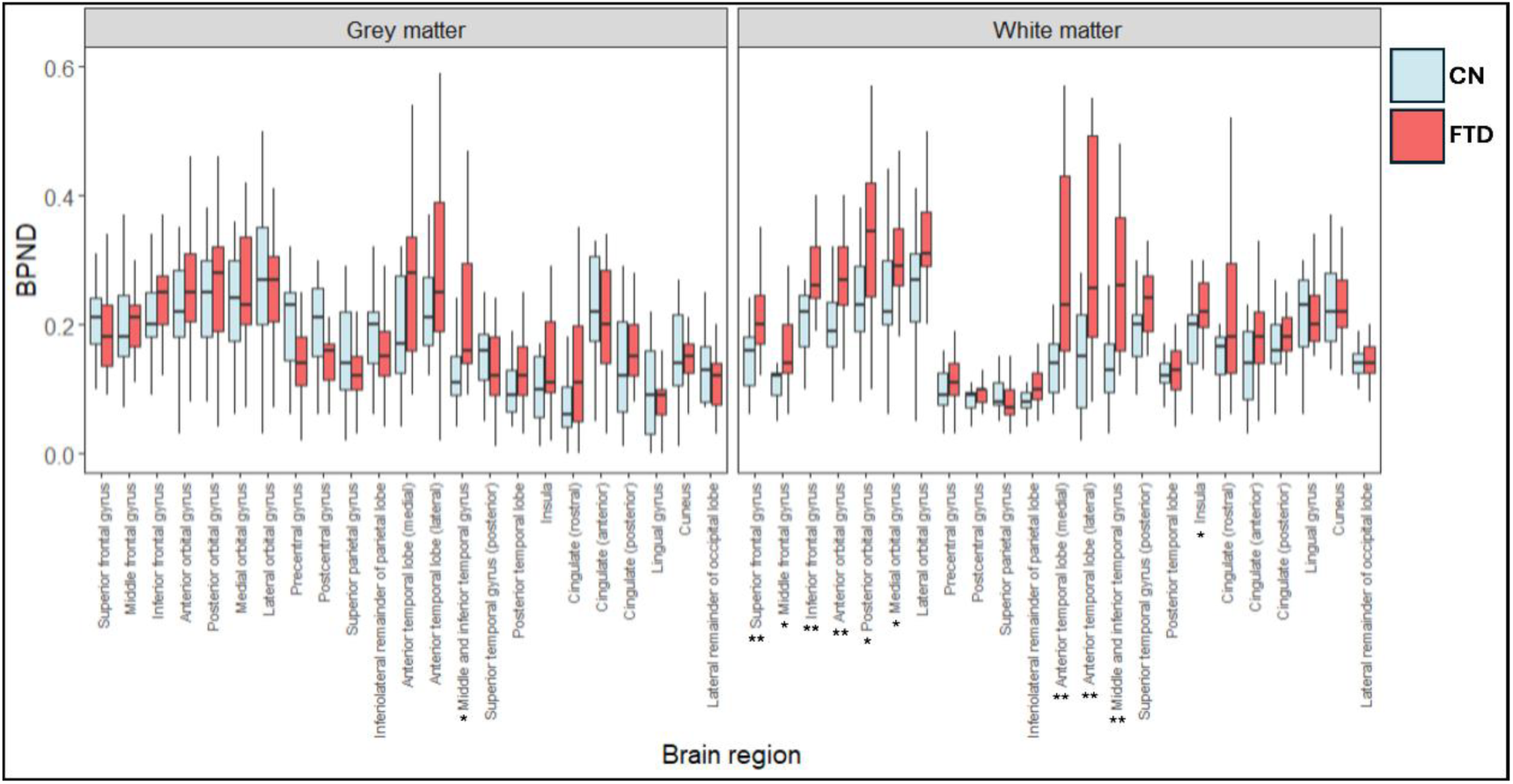
Differences in TSPO BP_ND_ between patients with FTD and controls in grey and white matter separately. Differences were assessed with multiple Mann-Whitney U tests, corrected for multiple comparisons with FDR correction. *p-FDR<0.01, **p-FDR<0.01. Abbreviations: BP_ND_=Non-displaceable binding potential; CN=Controls; FTD=Frontotemporal Demetia; TSPO=Translocator protein.

**Supplementary figure 2:**
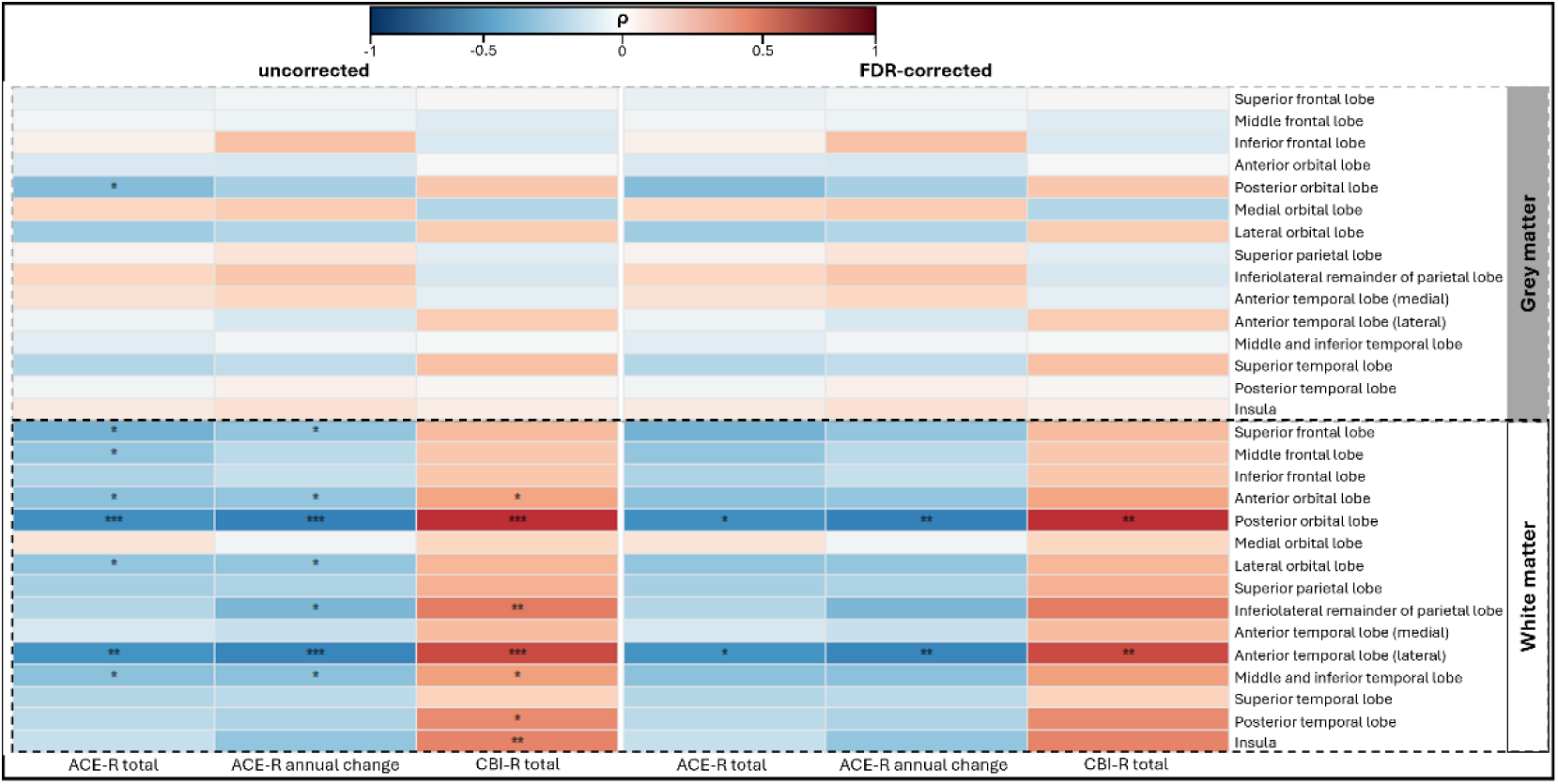
Spearman correlations between regional grey and white matter regional TSPO BP_ND_ and cognitive/behavioural assessment scores. Left heatmaps show uncorrected values while right heatmaps show FDR-corrected associations. *p<0.01, **FDR<0.01, ***p<0.001. Abbreviations: ACE-R=Addenbrooke’s cognitive examination revised; BP_ND_=Non-displaceable binding potential CBI-R=Cambridge behavioural inventory revised; TSPO=Translocator protein.

**Supplementary figure 3:**
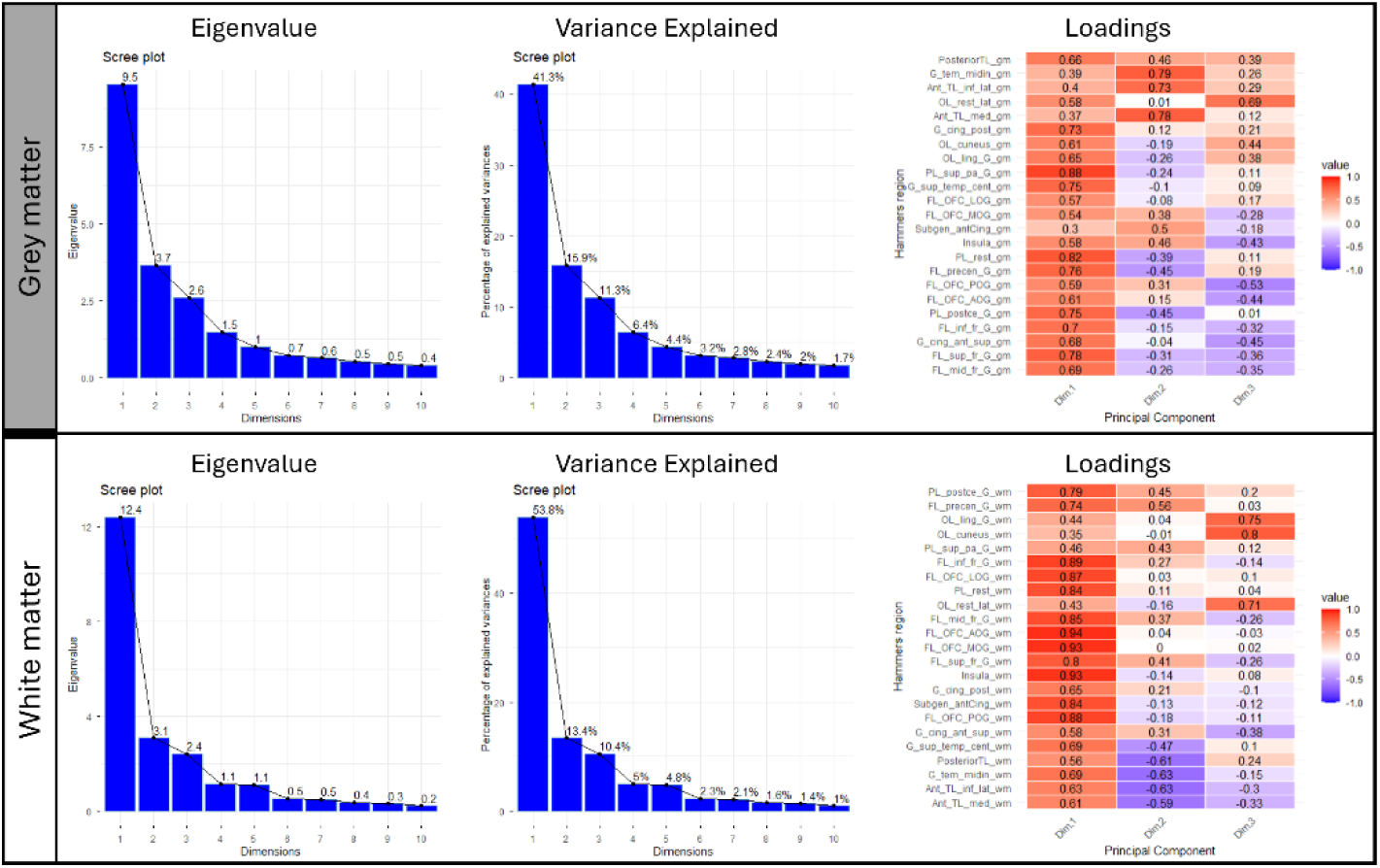
Principal component analysis eigenvalue and variance explained scree plots and PCA loadings for regional TSPO PET data. Abbreviations: PCA=Principal component analysis; TSPO=Translocator protein.

**Supplementary figure 4:**
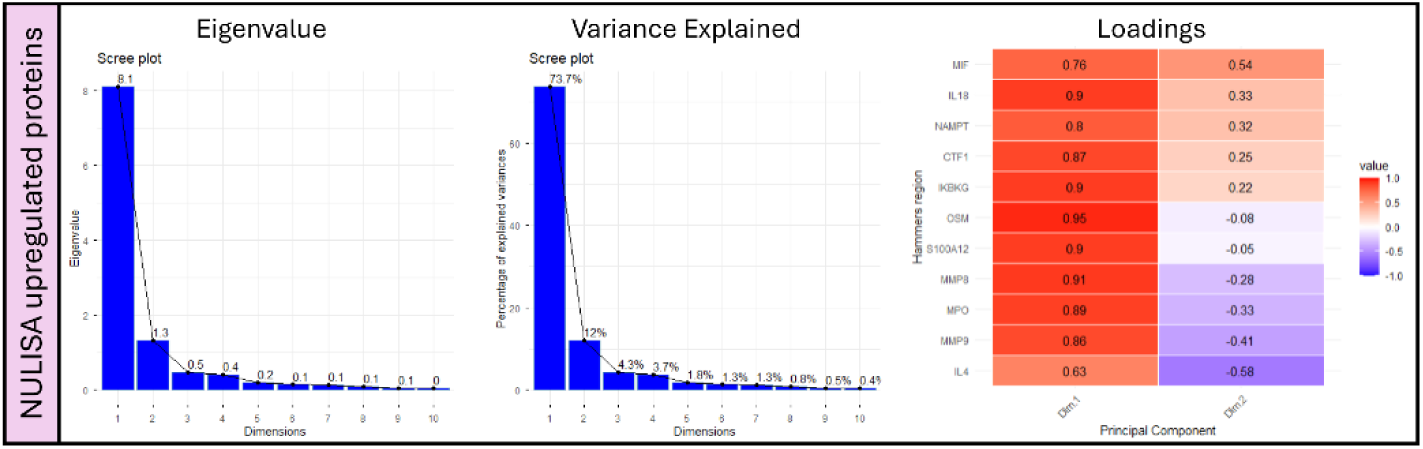
Principal component analysis eigenvalue and variance explained scree plots and PCA loadings for NULISA inflammation panel upregulated proteins data. Abbreviations: PCA=Principal component analysis.

## Notes

### Competing Interest Statement

The authors have declared no competing interest.

### Author Declarations

The study protocol was approved by the National Research Ethics Service’s East of England - Cambridge Central Committee (Reference: 13/EE/0104) and the UK Administration of Radioactive Substances Advisory Committee.

